# Efficacy and Safety of Low-Dose Oral Modafinil (100 mg Daily) for Cancer-Related Fatigue in Patients Undergoing Curative Radiotherapy: A Stratified, Single-Blind, Randomized Placebo-Controlled Trial

**DOI:** 10.64898/2026.12.06.26369142

**Authors:** Swaroop Revannasiddaiah, Mukesh Sharma, Priyanka Thakur, Tapesh Bhattacharyya, Siddharth Vats, Muninder Negi, Ratti Ram Negi, Aman Sharma, Manish Gupta, Madhup Rastogi, Manoj Kumar Gupta, Rajeev Kumar Seam

**Author notes:** Corresponding Author: Dr. Swaroop Revannasiddaiah, MD, DM (Medical & Radiation Oncologist, Bengaluru, India; formerly Department of Radiotherapy, IGMC Shimla). Email: [ ].

## Abstract

**Background:** Cancer-related fatigue (CRF) affects 70%–100% of patients undergoing radiotherapy (RT), severely impairing functional status and quality of life (QOL). While the eugeroic agent modafinil has been studied in post-treatment cancer survivors and chemotherapy cohorts at 200 mg/day, prospective randomized evidence evaluating low-dose modafinil (100 mg/day) initiated concurrently with curative-intent RT remains limited.

**Methods:** Between July 1, 2010, and June 30, 2011, 363 patients scheduled for radical-intent RT at Indira Gandhi Medical College, Shimla, were screened. Eligible non-anemic (hemoglobin ≥10.0 g/dL), normotensive patients aged 18–70 years with Karnofsky Performance Status (KPS) ≥60 were stratified by primary site, stage, treatment modality (RT alone, post-neoadjuvant chemotherapy [NACT], or concurrent chemoradiotherapy [CRT]), and baseline KPS (60–70 vs. 80–100), and randomized (1:1, single-blind) to oral modafinil 100 mg once daily (Arm M) or matching placebo (pyridoxine 10 mg, Arm P) from Day 1 of RT until first post-RT follow-up. Fatigue was assessed weekly via the Brief Fatigue Inventory (BFI, 0–90) and at baseline and first follow-up via the Fatigue Symptom Inventory (FSI, 0–131). Secondary endpoints included Spitzer Quality of Life Index (SQLI, 0–10), KPS, body weight, blood pressure, and hematologic/biochemical safety.

**Results:** Of 217 randomized patients (108 Arm M, 109 Arm P), 186 completed per-protocol treatment and were analyzed (91 Arm M, 95 Arm P; mean age 53.6 +/- 9.9 years; 56.5% male; 45.7% head and neck, 20.4% abdominopelvic, 15.6% breast, 14.5% lung). Baseline characteristics were well balanced. From baseline to first follow-up, mean BFI decreased by −9.54 +/- 17.24 points in Arm M (41.46 +/- 16.50 to 31.91 +/- 14.16; p < 0.0001) versus an increase of +7.13 +/- 15.20 points in Arm P (42.13 +/- 14.11 to 49.25 +/- 17.22; p < 0.0001; between-arm difference −16.67, 95% CI −21.37 to −11.98, p < 0.0001). Mean FSI decreased by −15.70 +/- 28.08 in Arm M versus +13.96 +/- 25.50 in Arm P (between-arm difference −29.66, 95% CI −37.40 to −21.92, p < 0.0001). SQLI improved significantly in Arm M (+1.19 +/- 1.84 vs. −0.02 +/- 1.69 in Arm P; p < 0.0001), and KPS improved in 49.5% vs. 22.1% of patients at first follow-up (p = 0.0001). Subgroup analysis revealed greatest benefit in patients with moderate (BFI 31-60; Δ −11.8 vs. +6.1, p < 0.0001) and severe (BFI 61-90; Δ −25.8 vs. −6.5, p = 0.012) baseline fatigue, whereas patients with mild baseline fatigue (BFI 0-30) showed no net reduction (+4.5 vs. +13.2). Arm M preserved body weight (−0.51 +/- 2.07 kg vs. −2.43 +/- 2.02 kg in Arm P; p < 0.0001) but exhibited modest elevations in mean systolic (+10.48 mmHg, p < 0.0001) and diastolic (+3.87 mmHg, p = 0.0009) blood pressure.

**Conclusions:** Once-daily oral modafinil (100 mg) is well tolerated and significantly mitigates radiation-induced fatigue, preserves body weight, and improves performance status and QOL in patients undergoing curative radiotherapy, particularly among those presenting with moderate-to-severe baseline fatigue. Routine blood pressure monitoring is warranted during administration.

**Trial Registration:** Prospectively registered on ClinicalTrials.gov, Identifier: NCT01440621 (accessible at https://clinicaltrials.gov/study/NCT01440621).

## 1. INTRODUCTION

Advancements in multimodality oncologic therapy have converted many previously fatal malignancies into curable or chronic conditions, placing survivorship and treatment-related symptom control at the forefront of clinical oncology [1]. Among the constellation of symptoms experienced during active cancer therapy— including pain, mucositis, anorexia, and nausea—cancer-related fatigue (CRF) is the most prevalent and debilitating [2,3]. Recognized as a distinct clinical entity in the International Classification of Diseases, 10th Revision (ICD-10), CRF is defined by the National Comprehensive Cancer Network (NCCN) as a distressing, persistent, subjective sense of physical, emotional, and/or cognitive tiredness or exhaustion related to cancer or cancer treatment that is not proportional to recent activity, is not relieved by rest or sleep, and interferes with usual functioning [1,7,9].

While CRF affects 60%-90% of oncology patients overall, its incidence approaches 70%-100% in patients undergoing external-beam radiotherapy (RT) [4–7,15]. Longitudinal studies demonstrate that radiation-induced fatigue typically escalates progressively over the first three weeks of fractionated RT, reaches a plateau during weeks four and five, and may persist for months or years after treatment completion [25–28,36,37]. Despite its profound impact on global quality of life (QOL) and treatment adherence, CRF remains under-recognized and undertreated in routine clinical practice [13,14,28,38].

Pathophysiologically, non-anemic CRF during localized or regional irradiation is driven by neuro-immune signaling, peripheral release of pro-inflammatory cytokines (interleukin-1β [IL-1β], IL-6, tumor necrosis factor-α [TNF-α]), hypothalamic-pituitary-adrenal axis dysregulation, circadian rhythm disruption, and declining neuromuscular efficiency rather than isolated psychological distress [10,11,29–35]. Consequently, counseling alone yields inconsistent benefit, and structured aerobic exercise programs may be unsafe or unfeasible in patients with cytopenias, bone metastases, cardiopulmonary compromise, or acute radiation toxicity [3]. Pharmacologically, amphetamine stimulants such as methylphenidate carry risks of cardiovascular toxicity, insomnia, and dependence [16], while erythropoiesis-stimulating agents (ESAs) are ineffective in non-anemic patients and carry regulatory warnings regarding tumor progression and thromboembolic mortality [15].

Modafinil (2-[(diphenylmethyl)sulfinyl]acetamide) is a non-amphetamine eugeroic agent that promotes wakefulness, vigilance, and motivation primarily via selective occupancy of dopamine and norepinephrine transporters and modulation of hypothalamic wake-promoting circuits without the sympathomimetic abuse liability of classic psychostimulants [18,19]. Although prior pilot studies and phase III chemotherapy trials suggested that modafinil (typically dosed at 200 mg/day) alleviates severe CRF [20–22,42–46], randomized controlled evidence evaluating modafinil specifically during fractionated RT—and at a lower 100 mg/day dose tailored to lower average body mass in South Asian populations—has been lacking. We therefore conducted a prospective, stratified, single-blind, randomized placebo-controlled trial (ClinicalTrials.gov Identifier: NCT01440621) to evaluate the efficacy, subgroup responsiveness, and physiological safety of oral modafinil 100 mg daily in patients receiving curative-intent radiotherapy.

## 2. MATERIALS AND METHODS

### 2.1 Study Design, Setting, and Trial Registration

This prospective, single-blind, two-arm, stratified randomized controlled trial was conducted in the Department of Radiotherapy and Oncology at Indira Gandhi Medical College (IGMC), Shimla, India, over a one-year enrollment period from July 1, 2010, to June 30, 2011. The trial was prospectively registered on ClinicalTrials.gov under the registration number NCT01440621 (accessible at https://clinicaltrials.gov/study/NCT01440621). The study protocol was approved by the institutional academic and ethics committee, and written informed consent was obtained from all participants prior to enrollment. Reporting adheres to the CONSORT 2010 guidelines.

### 2.2 Eligibility Criteria

Adult patients (aged >18 and <70 years) scheduled to receive radical-intent external-beam radiotherapy (delivered via Cobalt-60 teletherapy units) were screened prior to treatment initiation. Inclusion required a baseline Karnofsky Performance Status (KPS) ≥60, baseline hemoglobin ≥10.0 g/dL, normal baseline liver function tests (serum bilirubin, aspartate aminotransferase [AST/SGOT], alanine aminotransferase [ALT/SGPT], alkaline phosphatase) and renal function tests (blood urea, serum creatinine), normotension (pre-enrollment blood pressure <140/90 mmHg without uncontrolled hypertension), and normal random blood glucose without diabetes mellitus. Exclusion criteria comprised hematologic malignancies, palliative treatment intent, active chronic infections (such as tuberculosis), pre-existing cardiac or pulmonary dysfunction, or inability to comply with oral medication and weekly follow-up.

### 2.3 Stratification, Randomization, and Blinding

To prevent selection bias and balance known clinical modifiers of CRF, eligible patients were stratified prior to randomization according to: (1) primary tumor site and stage; (2) treatment sequence/modality (RT alone, post-neoadjuvant chemotherapy [NACT] followed by RT, or concurrent chemoradiotherapy [CRT]); and (3) baseline performance status (KPS 60-70 vs. KPS 80-100). Within each stratum, patients were randomized 1:1 into the experimental arm (Arm M) or control arm (Arm P). The study employed a single-blind design in which patients were masked to treatment allocation.

### 2.4 Treatment Protocol

Patients assigned to Arm M received standard curative RT plus oral modafinil 100 mg once daily, administered between 08:00 and 11:00 AM with or immediately after breakfast, starting on Day 1 of RT and continuing uninterrupted through the first post-RT follow-up visit (approximately 4 weeks after RT completion; patients wishing to continue thereafter were permitted to do so). Patients in Arm P received standard curative RT plus a matching oral placebo (pyridoxine 10 mg tablet once daily), selected for identical size and color appearance and negligible anti-fatigue activity, particularly given routine institutional multivitamin supplementation across both arms. Disease-specific surgical, neoadjuvant, or concurrent chemotherapy regimens followed institutional protocols.

### 2.5 Outcome Measures and Assessment Schedule

All patients underwent baseline evaluation on Day 1 of RT, weekly assessments every Friday during RT (chosen to standardize inter-assessment intervals and eliminate confounding from weekend treatment breaks), and a formal post-treatment assessment at the first follow-up visit. For illiterate participants, validated questionnaire items were verbally administered in their native language by trained clinical personnel.

1. Brief Fatigue Inventory (BFI): Assessed at baseline, weekly every Friday during RT, and at first follow-up. The 9-item instrument measures fatigue severity and interference over the preceding 24 hours on 0-10 numeric rating scales (cumulative score 0-90; higher scores indicate worse fatigue), stratified into mild (0-30), moderate (31-60), and severe (61-90) fatigue [39].
2. Fatigue Symptom Inventory (FSI): Assessed at baseline and first follow-up to capture multidimensional fatigue intensity, duration, and daily interference over longer intervals (13 scored items, cumulative range 0-131; higher scores indicate greater fatigue) [40].
3. Spitzer Quality of Life Index (SQLI): Assessed at baseline and first follow-up across five domains— activity, daily living, health, support/social relations, and outlook (scored 0-2 per domain; total score 0-10, higher scores indicate better QOL) [41].
4. Karnofsky Performance Status (KPS): Clinician-rated functional status (0-100) recorded at baseline, weekly during RT, and at first follow-up, categorized at End of RT and first follow-up as improved (≥10-point gain), stable (0-point change), or declined (≥10-point loss).
5. Safety and Physiological Monitoring: Body weight and seated systolic/diastolic blood pressure were recorded weekly; hemoglobin, total leukocyte count (TLC), serum urea, serum creatinine, and liver function tests were evaluated at baseline, mid-RT, and end of RT.

### 2.6 Statistical Analysis

Data from per-protocol completers were analyzed using SPSS v16, GraphPad, and Python (SciPy/StatsModels). Continuous variables are summarized as mean ± standard deviation (SD) or median with interquartile range (IQR), and categorical variables as counts and percentages. Within-arm longitudinal changes from baseline to end of RT and first follow-up were evaluated using paired Student’s t-tests and repeated-measures analysis of variance (ANOVA). Between-arm comparisons of baseline characteristics and mean change scores (Δ) were performed using Welch’s two-sample t-test (and corroborated with non-parametric Mann-Whitney U tests), with 95% confidence intervals (CIs) calculated for between-arm differences. Categorical transitions in KPS and baseline proportions were compared using Fisher’s exact test or Pearson’s chi-square test. Pre-specified subgroup analyses examined treatment response across baseline BFI severity strata, median age (≤55 vs. >55 years), primary tumor site, and treatment modality. Two-sided p-values <0.05 were considered statistically significant.

## 3. RESULTS

### 3.1 Patient Disposition and Baseline Characteristics

Between July 2010 and June 2011, 363 patients were assessed for eligibility (Figure 1). Of these, 146 were excluded prior to randomization: 99 did not meet clinical or laboratory inclusion criteria (predominantly baseline hypertension, hyperglycemia, anemia, or hepatic/renal dysfunction), 32 had treatment intent revised to palliative prior to RT initiation, and 15 did not return for treatment. The remaining 217 patients were randomized to Arm M (n = 108) or Arm P (n = 109).

**Figure 1.**
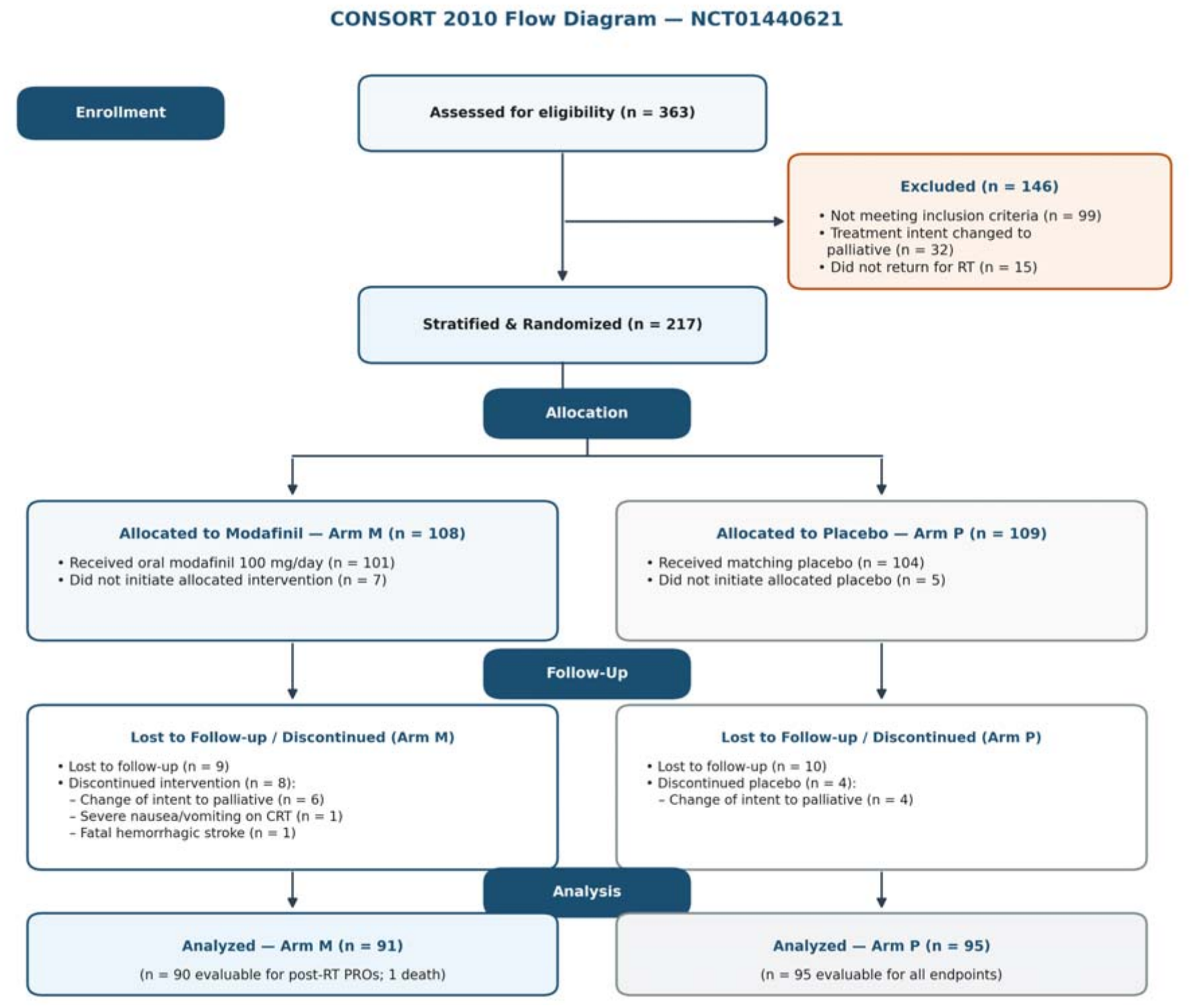
CONSORT 2010 Flow Diagram detailing patient screening, stratified randomization, allocation, follow-up, and per-protocol analysis in NCT01440621.

In Arm M, 7 patients did not initiate protocol therapy, 9 were lost to follow-up, and 8 discontinued treatment during RT (6 due to disease progression/change of intent to palliative care, 1 due to severe nausea and vomiting while receiving concurrent cisplatin-based chemoradiation for cervical adenocarcinoma, and 1 due to fatal hemorrhagic stroke in a patient with locally advanced nasopharyngeal carcinoma with intracranial extension receiving therapeutic anticoagulation for baseline internal jugular vein thrombosis). In Arm P, 5 patients did not initiate placebo, 10 were lost to follow-up, and 4 discontinued due to transition to palliative intent. Thus, 186 patients (91 in Arm M and 95 in Arm P) completed protocol treatment and formed the primary analysis cohort (one patient in Arm M expired during RT and lacked post-RT patient-reported outcome scores, yielding n = 90 evaluable for post-RT BFI, FSI, and SQLI).

Demographic, clinical, hematologic, and baseline patient-reported outcome variables were well balanced between Arm M and Arm P with no statistically significant differences (Table 1). Overall mean age was 53.6 ± 9.9 years (median 56 years, IQR 49–60), 56.5% were male, and median baseline KPS was 80 (IQR 80–80) in both arms. Head and neck squamous cell carcinoma was the predominant malignancy (45.7%), followed by abdominopelvic (20.4%), breast (15.6%), and lung (14.5%) cancers. Most patients had received prior NACT (78.0%), while 21.5% received concurrent CRT and 13.4% received RT alone without systemic therapy.

**Table 1.** Baseline Demographic, Clinical, Laboratory, and Patient-Reported Outcome Characteristics.

| **Characteristic** | **Overall (N = 186)** | **Arm M: Modafinil (n = 91)** | **Arm P: Placebo (n = 95)** | **p-value** |
|---|---|---|---|---|
| Age, years — Mean ± SD | 53.61 ± 9.91 | 54.13 ± 9.50 | 53.12 ± 10.30 | 0.49 |
| Age, years — Median (IQR) | 56 (49–60) | 56 (49–60) | 55 (49–60) | 0.61 |
| Age 18–30 years, n (%) | 6 (3.2%) | 2 (2.2%) | 4 (4.2%) | 0.78* |
| Age 31–35 years, n (%) | 6 (3.2%) | 4 (4.4%) | 2 (2.1%) |  |
| Age 36–40 years, n (%) | 7 (3.8%) | 3 (3.3%) | 4 (4.2%) |  |
| Age 41–45 years, n (%) | 15 (8.1%) | 7 (7.7%) | 8 (8.4%) |  |
| Age 46–50 years, n (%) | 31 (16.7%) | 13 (14.3%) | 18 (18.9%) |  |
| Age 51–55 years, n (%) | 26 (14.0%) | 13 (14.3%) | 13 (13.7%) |  |
| Age 56–60 years, n (%) | 54 (29.0%) | 28 (30.8%) | 26 (27.4%) |  |
| Age 61–65 years, n (%) | 32 (17.2%) | 17 (18.7%) | 15 (15.8%) |  |
| Age 66–70 years, n (%) | 9 (4.8%) | 4 (4.4%) | 5 (5.3%) |  |
| Male sex, n (%) | 105 (56.45%) | 52 (57.14%) | 53 (55.79%) | 0.88 |
| Female sex, n (%) | 81 (43.55%) | 39 (42.86%) | 42 (44.21%) | 0.88 |
| Body weight, kg — Mean ± SD | 54.91 ± 5.99 | 55.07 ± 6.60 | 54.76 ± 5.36 | 0.73 |
| Baseline KPS — Median (IQR) | 80 (80–80) | 80 (80–80) | 80 (80–80) | 0.60 |
| Baseline KPS 60–70, n (%) | 27 (14.52%) | 14 (15.38%) | 13 (13.68%) | 0.84 |
| Baseline KPS 80–90, n (%) | 159 (85.48%) | 77 (84.62%) | 82 (86.32%) | 0.84 |
| Primary Tumor Site, n (%) |  |  |  | 0.97 |
| Head and Neck | 85 (45.70%) | 43 (47.25%) | 42 (44.21%) |  |
| Abdomino-pelvic | 38 (20.43%) | 17 (18.68%) | 21 (22.11%) |  |
| Breast | 29 (15.59%) | 14 (15.38%) | 15 (15.79%) |  |
| Lung | 27 (14.52%) | 14 (15.38%) | 13 (13.68%) |  |
| Other (Esophagus, Sarcoma, NHL) | 7 (3.76%) | 3 (3.30%) | 4 (4.21%) |  |
| **Treatment Modality, n (%)** |  |  |  |  |
| Prior Neoadjuvant Chemotherapy | 145 (77.96%) | 72 (79.12%) | 73 (76.84%) | 0.73 |
| Post-operative Radiotherapy | 59 (31.72%) | 27 (29.67%) | 32 (33.68%) | 0.64 |
| Concurrent Chemoradiotherapy | 40 (21.51%) | 16 (17.58%) | 24 (25.26%) | 0.22 |
| Radiotherapy Alone (no chemo) | 25 (13.44%) | 13 (14.29%) | 12 (12.63%) | 0.83 |
| **Baseline Laboratory & Hemodynamics** |  |  |  |  |
| Hemoglobin, g/dL — Mean ± SD | 10.98 ± 0.84 | 11.08 ± 0.96 | 10.89 ± 0.69 | 0.13 |
| Total Leukocyte Count, /µL | 5887 ± 1394 | 5872 ± 1538 | 5901 ± 1248 | 0.89 |
| Systolic BP, mmHg — Mean ± SD | 121.34 ± 9.83 | 119.19 ± 9.73 | 123.41 ± 9.52 | 0.003 |
| Diastolic BP, mmHg — Mean ± SD | 77.02 ± 7.09 | 76.35 ± 7.41 | 77.66 ± 6.75 | 0.21 |
| **Baseline Fatigue & QOL Scores** |  |  |  |  |
| Baseline BFI (0–90) — Mean ± SD | 41.70 ± 15.29 | 41.26 ± 16.51 | 42.13 ± 14.11 | 0.70 |
| Mild BFI (0–30), n (%) | 56 (30.11%) | 28 (30.77%) | 28 (29.47%) | 0.09* |
| Moderate BFI (31–60), n (%) | 105 (56.45%) | 46 (50.55%) | 59 (62.11%) |  |
| Severe BFI (61–90), n (%) | 25 (13.44%) | 17 (18.68%) | 8 (8.42%) |  |
| Baseline FSI (0–131) — Mean ± SD | 65.64 ± 22.36 | 66.84 ± 24.87 | 64.46 ± 19.71 | 0.47 |
| Baseline SQLI (0–10) — Mean ± SD | 4.64 ± 1.44 | 4.82 ± 1.52 | 4.46 ± 1.35 | 0.09 |

*Abbreviations: BFI, Brief Fatigue Inventory; BP, blood pressure; FSI, Fatigue Symptom Inventory; IQR, interquartile range; KPS, Karnofsky Performance Status; NHL, non-Hodgkin lymphoma; SD, standard deviation; SQLI, Spitzer Quality of Life Index. \*Chi-square p-value across non-overlapping age brackets (p = 0.78) and baseline BFI severity categories (p = 0.09).*

### 3.2 Primary Efficacy Outcomes: Longitudinal Fatigue Scores (BFI and FSI)

Modafinil produced a rapid, sustained, and statistically highly significant reduction in cancer-related fatigue across both validated instruments, whereas patients receiving placebo experienced progressive fatigue accumulation throughout radiotherapy that persisted at first follow-up (Table 2, Figure 2A, Figure 3A).

**Figure 2.**
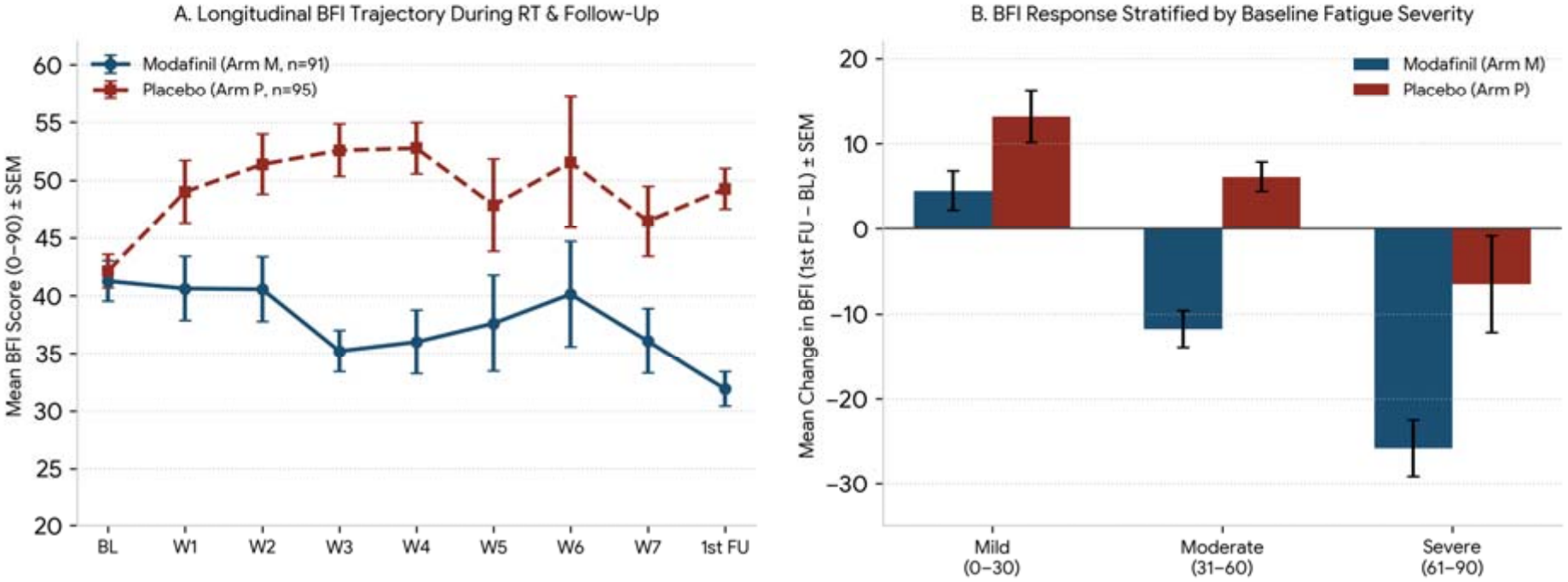
(A) Weekly Brief Fatigue Inventory (BFI) trajectory from baseline (BL) through Weeks 1–7 (W1–W7) of radiotherapy and first post-RT follow-up (1st FU). (B) Mean change in BFI from baseline to first follow-up stratified by baseline fatigue severity (Mild 0–30, Moderate 31–60, Severe 61–90). Error bars denote ±1 standard error of the mean (SEM).

**Figure 3.**
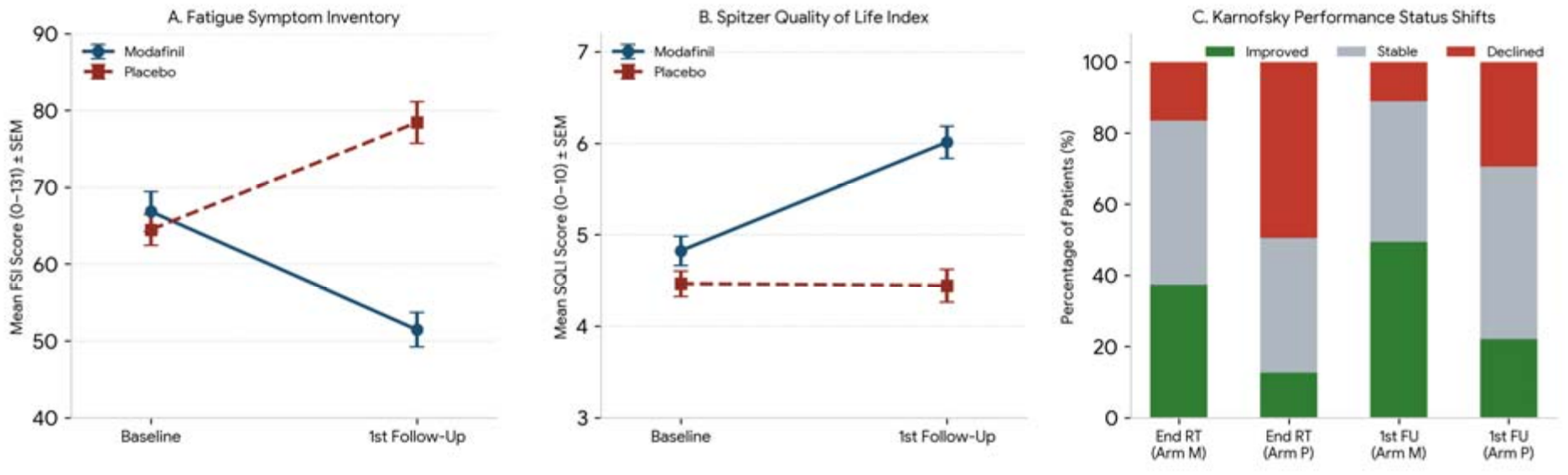
Pre- and post-treatment comparisons of (A) Fatigue Symptom Inventory (FSI), (B) Spitzer Quality of Life Index (SQLI), and (C) categorical Karnofsky Performance Status (KPS) transitions at End of RT and first follow-up (1st FU) between Modafinil (Arm M) and Placebo (Arm P).

**Table 2.** Longitudinal Efficacy, Functional Status, and Physiological Safety Outcomes by Treatment Arm.

| **Outcome Parameter** | **Arm M: Modafinil<br>(Mean ± SD)** | **Arm P: Placebo<br>(Mean ± SD)** | **Between-Arm Δ Diff<br>(95% CI)** | **p-value\*** |
|---|---|---|---|---|
| **Brief Fatigue Inventory (BFI, 0–90)** |  |  |  |  |
| Baseline | 41.46 ± 16.50 | 42.13 ± 14.11 | — | 0.70 |
| End of RT | 34.04 ± 15.36 | 49.80 ± 16.09 | — | <0.0001 |
| Δ (End of RT − Baseline) | −7.41 ± 16.48 | +7.67 ± 14.32 | −15.08 (−19.54 to −10.63) | <0.0001 |
| 1st Post-RT Follow-up | 31.91 ± 14.16 | 49.25 ± 17.22 | — | <0.0001 |
| Δ (1st Follow-up − Baseline) | −9.54 ± 17.24 | +7.13 ± 15.20 | −16.67 (−21.37 to −11.98) | <0.0001 |
| **Fatigue Symptom Inventory (FSI, 0–131)** |  |  |  |  |
| Baseline | 67.13 ± 24.84 | 64.46 ± 19.71 | — | 0.47 |
| 1st Post-RT Follow-up | 51.43 ± 21.27 | 78.42 ± 26.40 | — | <0.0001 |
| Δ (1st Follow-up − Baseline) | −15.70 ± 28.08 | +13.96 ± 25.50 | −29.66 (−37.40 to −21.92) | <0.0001 |
| **Spitzer Quality of Life Index (SQLI, 0–10)** |  |  |  |  |
| Baseline | 4.82 ± 1.53 | 4.46 ± 1.35 | — | 0.09 |
| 1st Post-RT Follow-up | 6.01 ± 1.66 | 4.44 ± 1.73 | — | <0.0001 |
| Δ (1st Follow-up − Baseline) | +1.19 ± 1.84 | −0.02 ± 1.69 | +1.21 (+0.70 to +1.72) | <0.0001 |
| **Karnofsky Performance Status (KPS) Shifts** |  |  |  |  |
| Improved at End of RT, n (%) | 34 / 91 (37.36%) | 12 / 95 (12.63%) | +24.73% (+12.7% to +36.8%) | 0.00015 |
| Declined at End of RT, n (%) | 15 / 91 (16.48%) | 47 / 95 (49.47%) | −32.99% (−45.6% to −20.4%) | <0.0001 |
| Improved at 1st Follow-up, n (%) | 45 / 91 (49.45%) | 21 / 95 (22.11%) | +27.34% (+14.1% to +40.6%) | 0.00012 |
| Declined at 1st Follow-up, n (%) | 10 / 91 (10.99%) | 28 / 95 (29.47%) | −18.48% (−29.7% to −7.3%) | 0.0019 |
| **Anthropometric, Hemodynamic & Lab Changes (End of RT − Baseline)** |  |  |  |  |
| Δ Body Weight, kg | −0.51 ± 2.07 | −2.43 ± 2.02 | +1.93 (+1.34 to +2.51) | <0.0001 |
| Δ Systolic BP, mmHg | +10.48 ± 12.53 | −0.21 ± 14.83 | +10.69 (+6.75 to +14.63) | <0.0001 |
| Δ Diastolic BP, mmHg | +3.87 ± 10.76 | +1.26 ± 12.02 | +2.60 (−0.67 to +5.88) | 0.12 |
| Δ Hemoglobin, g/dL | −0.28 ± 1.00 | −0.13 ± 0.86 | −0.15 (−0.42 to +0.12) | 0.27 |
| Δ Total Leukocyte Count, /µL | +97 ± 1988 | +889 ± 1896 | −792 (−1351 to −234) | 0.0060 |
| Δ Serum Urea, mg/dL | +0.53 ± 9.45 | +3.45 ± 8.81 | −2.93 (−5.55 to −0.30) | 0.030 |
| Δ Serum Creatinine, mg/dL | +0.10 ± 0.28 | +0.05 ± 0.25 | +0.05 (−0.03 to +0.13) | 0.21 |

*Note: Paired longitudinal BFI, FSI, and SQLI analyses include n = 90 in Arm M and n = 95 in Arm P (1 patient in Arm M expired during RT). \*Between-arm p-values derived from Welch's two-sample t-test for continuous change scores and Fisher's exact test for categorical KPS shifts.*

In Arm M, mean BFI declined from 41.46 ± 16.50 at baseline to 34.04 ± 15.36 at the end of RT (mean change −7.41 ± 16.48; paired p < 0.0001 and further to 31.91 ± 14.16 at first follow-up (mean change −9.54 ± 17.24, representing a 23.0% relative reduction from baseline; paired p < 0.0001). Conversely, in Arm P, mean BFI rose steeply during the first 3-4 weeks of irradiation, reaching 49.80 ± 16.09 at end of RT (+7.67 ± 14.32; paired p < 0.0001) and remaining elevated at 49.25 ± 17.22 at first follow-up (+7.13 ± 15.20, a 16.9% relative worsening; paired p < 0.0001). The net between-arm treatment difference in BFI change was −15.08 points (95% CI −19.54 to −10.63; p < 0.0001) at the end of RT and −16.67 points (95% CI −21.37 to −11.98; p < 0.0001) at first follow-up.

Concordant divergence was observed on the Fatigue Symptom Inventory. Between baseline and first follow-up, mean FSI decreased by −15.70 ± 28.08 points in Arm M (67.13 ± 24.84 to 51.43 ± 21.27; paired p < 0.0001) while increasing by +13.96 ± 25.50 points in Arm P (64.46 ± 19.71 to 78.42 ± 26.40; paired p < 0.0001), yielding a highly significant between-arm difference of −29.66 points (95% CI −37.40 to −21.92; p < 0.0001).

### 3.3 Quality of Life (SQLI) and Performance Status (KPS)

Quality of life improved substantially in the modafinil arm, with mean SQLI increasing from 4.82 ± 1.53 at baseline to 6.01 ± 1.66 at first follow-up (mean change +1.19 ± 1.84; paired p < 0.0001), whereas SQLI remained unchanged in the placebo arm (4.46 ± 1.35 to 4.44 ± 1.73; mean change −0.02 ± 1.69; paired p = 0.90), resulting in a between-arm gain of +1.21 points (95% CI +0.70 to +1.72; p < 0.0001; Figure 3B).

Clinician-assessed functional capacity mirrored patient-reported outcomes (Figure 3C). At the end of RT, KPS improved in 37.36% (34/91) of patients in Arm M versus 12.63% (12/95) in Arm P (Fisher’s exact p = 0.00015), whereas functional decline occurred in only 16.48% (15/91) of Arm M patients compared with 49.47% (47/95) in Arm P (p < 0.0001). At first follow-up, KPS improvement was sustained in 49.45% (45/91) of Arm M versus 22.11% (21/95) of Arm P (p = 0.00012), while KPS decline affected 10.99% (10/91) versus 29.47% (28/95), respectively (p = 0.0019).

### 3.4 Subgroup Analyses: Baseline Severity, Age, Tumor Site, and Treatment Modality

Stratification by baseline fatigue severity revealed a pronounced baseline-dependent therapeutic gradient (Table 3, Figure 2B). Among patients presenting with mild baseline fatigue (BFI 0-30; n = 56), fatigue increased during RT in both arms, although the magnitude of worsening was significantly blunted with modafinil (+4.48 ± 12.14 vs. +13.18 ± 16.05 in Arm P; between-arm p = 0.028). In contrast, patients with moderate baseline fatigue (BFI 31-60; n = 105) experienced marked symptom relief on modafinil (−11.77 ± 14.33) compared with progressive worsening on placebo (+6.10 ± 13.71; between-arm p < 0.0001). The largest absolute benefit occurred in patients with severe baseline fatigue (BFI 61-90; n = 25), where modafinil reduced BFI by −25.82 ± 13.84 points versus −6.50 ± 16.17 points on placebo (between-arm p = 0.012).

**Table 3.** Subgroup Analysis of Mean Change in Fatigue (BFI, FSI) and Quality of Life (SQLI) from Baseline to First Follow-Up.

| **Subgroup** | **n (M / P)** | **Δ BFI (1st FU − BL)<br>Arm M vs. Arm P (p)** | **Δ FSI (1st FU − BL)<br>Arm M vs. Arm P (p)** | **Δ SQLI (1st FU − BL)<br>Arm M vs. Arm P (p)** |
|---|---|---|---|---|
| **Baseline Fatigue Severity** |  |  |  |  |
| Mild (BFI 0–30) | 28 / 28 | +4.48 vs. +13.18 (0.028) | +0.67 vs. +20.25 (0.0048) | +0.67 vs. −0.32 (0.025) |
| Moderate (BFI 31–60) | 46 / 59 | −11.77 vs. +6.10 (<0.0001) | −18.39 vs. +13.19 (<0.0001) | +1.37 vs. +0.05 (<0.0001) |
| Severe (BFI 61–90) | 17 / 8 | −25.82 vs. −6.50 (0.012) | −34.59 vs. −2.38 (0.0014) | +1.53 vs. +0.50 (0.28) |
| **Age Group (Median Split)** |  |  |  |  |
| Age ≤ 55 years | 42 / 49 | −10.02 vs. +9.04 (<0.0001) | −16.98 vs. +18.12 (<0.0001) | +1.44 vs. −0.02 (<0.0001) |
| Age > 55 years | 49 / 46 | −9.14 vs. +5.09 (0.00013) | −14.63 vs. +9.52 (<0.0001) | +0.98 vs. −0.02 (0.0098) |
| **Primary Tumor Site** |  |  |  |  |
| Head and Neck | 43 / 42 | −11.24 vs. +5.12 (0.00013) | −18.19 vs. +8.57 (<0.0001) | +1.12 vs. +0.40 (0.096) |
| Abdomino-pelvic | 17 / 21 | −10.41 vs. +8.71 (0.0015) | −19.47 vs. +20.19 (<0.0001) | +1.94 vs. −0.19 (<0.0001) |
| Breast | 14 / 15 | −9.29 vs. +10.60 (<0.0001) | −13.64 vs. +19.73 (<0.0001) | +1.21 vs. −0.53 (0.0087) |
| Lung | 14 / 13 | −2.71 vs. +5.77 (0.093) | −2.79 vs. +12.77 (0.100) | +0.36 vs. −0.54 (0.17) |
| **Treatment Modality** |  |  |  |  |
| Post-operative RT | 27 / 32 | −13.26 vs. +10.47 (<0.0001) | −21.74 vs. +21.38 (<0.0001) | +1.74 vs. −0.34 (<0.0001) |
| Prior NACT | 72 / 73 | −9.74 vs. +6.41 (<0.0001) | −15.51 vs. +12.07 (<0.0001) | +1.11 vs. +0.01 (0.00034) |
| Concurrent CRT | 16 / 24 | −7.47 vs. +10.25 (0.0061) | −14.27 vs. +20.46 (0.00043) | +1.80 vs. −0.12 (0.00079) |
| RT Alone (no chemo) | 13 / 12 | −11.31 vs. +5.67 (0.0044) | −22.77 vs. +12.92 (0.0015) | +1.54 vs. −0.08 (0.038) |

*Abbreviations: BL, baseline; CRT, chemoradiotherapy; FU, follow-up; NACT, neoadjuvant chemotherapy; RT, radiotherapy. p-values compare between-arm change scores via Welch's t-test.*

Across age strata dichotomized at the cohort median (≤55 vs. >55 years), modafinil produced statistically significant improvements over placebo in BFI, FSI, and SQLI in both younger and older adults (Table 3). When stratified by primary anatomical site, significant between-arm reductions in BFI and FSI were achieved in head and neck (p = 0.00013 and p < 0.0001), abdominopelvic (p = 0.0015 and p < 0.0001), and breast (p < 0.0001and p < 0.0001) malignancies, whereas patients with lung cancer (n = 27) exhibited only a non-significant numerical trend favoring modafinil (ΔBFI −2.71 vs. +5.77, p = 0.093; ΔFSI −2.79 vs. +12.77, p = 0.100). Notably, modafinil conferred significant anti-fatigue and QOL benefits across all treatment modality subgroups, including post-operative RT, prior NACT, concurrent CRT, and RT alone (all between-arm p < 0.04; Table 3).

### 3.5 Safety, Anthropometric, Hemodynamic, and Laboratory Outcomes

Low-dose modafinil (100 mg/day) was well tolerated with no treatment-related hepatic toxicity or psychiatric adverse events. Patients in Arm P experienced clinically significant weight loss over the course of RT (−2.43 ± 2.02 kg, from 54.76 ± 5.36 to 52.33 ± 5.45 kg; paired p < 0.0001), whereas body weight was preserved in Arm M (−0.51 ± 2.07 kg, from 55.07 ± 6.60 to 54.56 ± 6.69 kg; between-arm difference +1.93 kg, 95% CI +1.34 to +2.51, p < 0.0001).

Modafinil was associated with a statistically significant rise in mean systolic blood pressure from 119.19 ± 9.73 mmHg at baseline to 129.67 ± 7.95 mmHg at the end of RT (+10.48 ± 12.53 mmHg; paired p < 0.0001; between-arm difference +10.69 mmHg, p < 0.0001) and a modest within-arm rise in diastolic blood pressure (+3.87 ± 10.76 mmHg, from 76.35 ± 7.41 to 80.22 ± 8.40 mmHg; paired p = 0.0009; between-arm p = 0.12). At the end of RT, systolic readings ≥140 mmHg occurred in 11.0% (10/91) of Arm M patients versus 9.5% (9/95) of Arm P patients (maximum 146 vs. 144 mmHg), with no hypertensive emergencies or discontinuations for hypertension. Minor fluctuations in hemoglobin (−0.28 vs. −0.13 g/dL, between-arm p = 0.27), leukocyte count, blood urea, and serum creatinine remained within clinically acceptable bounds, and liver enzymes (AST, ALT, alkaline phosphatase, bilirubin) showed no significant alterations.

## 4. DISCUSSION

This randomized, placebo-controlled trial demonstrates that administering low-dose oral modafinil (100 mg once daily) from the start of curative radiotherapy significantly prevents radiation-induced fatigue escalation, accelerates symptom recovery at post-treatment follow-up, preserves body weight, and improves both clinician-rated performance status and patient-reported quality of life. While placebo-treated patients exhibited the classic trajectory of progressive fatigue peaking at weeks 3–4 of irradiation—consistent with longitudinal observations by Hickok et al. [7], Jean-Pierre et al. [9], and Janaki et al. [36]—modafinil reversed this trajectory, producing a net between-arm advantage of −16.7 points on the BFI and −29.7 points on the FSI at first follow-up.

A central finding of our subgroup analysis is the strong dependence of therapeutic magnitude on baseline fatigue severity. In the large phase III University of Rochester CCOP trial of 631 chemotherapy patients receiving modafinil 200 mg/day, Jean-Pierre et al. reported a significant interaction between treatment and baseline fatigue (p = 0.017), showing benefit exclusively in patients with severe baseline fatigue [22]. Our data extend this paradigm to the radiotherapy setting while revealing an important nuance: patients with severe baseline fatigue (BFI 61–90) achieved the largest absolute reduction (−25.8 vs. −6.5 points), patients with moderate baseline fatigue (BFI 31–60) achieved robust net relief (−11.8 vs. +6.1 points), and even among patients with mild baseline fatigue (BFI 0–30), modafinil attenuated the radiation-induced surge in fatigue (+4.5 vs. +13.2 points), albeit without reducing scores below baseline. Clinically, targeting modafinil to patients presenting with moderate-to-severe baseline CRF maximizes therapeutic yield while avoiding unnecessary polypharmacy in minimally symptomatic individuals.

Notably, our trial utilized a fixed 100 mg daily dose rather than the 200 mg daily dose common in Western trials, selected to match the lower mean body weight of our Indian patient cohort (mean 54.9 kg). Pharmacokinetic and dose-response studies indicate that clinical vigilance and anti-fatigue efficacy increase substantially between 50 and 200 mg/day with minimal incremental benefit and higher sympathetic adverse effects at higher doses [19,23]. Contrary to concerns that central stimulants might suppress appetite and exacerbate radiation-induced cachexia, patients in Arm M maintained stable body weight (−0.51 kg) compared to significant weight loss in Arm P (−2.43 kg). Improved daytime wakefulness, reduced somnolence, and better functional capacity likely enabled superior oral nutritional intake and hydration during intensive head and neck or pelvic irradiation.

Subgroup evaluation across tumor sites demonstrated robust efficacy in head and neck, abdominopelvic, and breast malignancies, as well as across post-operative, post-NACT, concurrent CRT, and RT-alone regimens. Conversely, patients with lung cancer (n = 27) derived no statistically significant fatigue or QOL benefit, contrasting with a small open-label pilot study by Spathis et al. [21] but aligning with subsequent randomized trials in non-small cell lung cancer where fixed structural dyspnea, impaired gas exchange, and cardiopulmonary limitation dominate symptom burden independent of central arousal pathways.

From a cardiovascular safety perspective, although no patient developed severe hypertension, Arm M exhibited a statistically significant mean increase of +10.5 mmHg in systolic blood pressure and +3.9 mmHg in diastolic blood pressure over the 5–7 week treatment course. Because modafinil elicits mild sympathomedullary activation [23], our strict exclusion of baseline hypertension (<140/90 mmHg) likely contributed to its favorable tolerability. In routine practice, baseline blood pressure screening and periodic hemodynamic monitoring should accompany modafinil initiation, and it should be used cautiously or avoided in patients with uncontrolled hypertension or significant cardiovascular disease.

Several limitations warrant consideration. First, the trial employed a single-blind rather than double-blind design, although objective outcomes (body weight, blood pressure, laboratory indices) and consistent multi-instrument concordance (BFI, FSI, SQLI, KPS) mitigate potential observer bias. Second, because patients were treated on Cobalt-60 teletherapy units with heterogeneous chemotherapy regimens tailored to stage and socioeconomic constraints, and strict eligibility criteria excluded anemic or comorbid patients, generalizability to modern intensity-modulated radiotherapy (IMRT) cohorts or medically frail populations requires confirmation. Finally, subgroup sample sizes—particularly in the lung cancer and RT-alone strata— limit statistical power for interaction testing.

## 5. CONCLUSIONS

Once-daily oral modafinil (100 mg) initiated concurrently with radical radiotherapy is an effective, well-tolerated pharmacological intervention for cancer-related fatigue. It significantly reduces multidimensional fatigue scores, prevents treatment-associated weight loss, and enhances functional performance status and quality of life, with the greatest clinical benefit observed in patients presenting with moderate-to-severe baseline fatigue. Baseline cardiovascular screening and routine blood pressure monitoring are recommended during therapy.

## Supporting information

Deidentified individual patient data

Consort Checklist

## Data Availability

All data produced in the present work are contained in the manuscript. Supplemental de-identified individual patient data will be made available upon reasonable request to the authors.

## DECLARATIONS & TRIAL INFORMATION

### Trial Registration

This clinical trial was prospectively registered on ClinicalTrials.gov under the registration number NCT01440621 (accessible at https://clinicaltrials.gov/study/NCT01440621).

### Ethics Approval and Consent to Participate

This study was conducted in the Department of Radiotherapy and Oncology, Indira Gandhi Medical College (IGMC), Shimla, India (enrollment period: July 1, 2010 – June 30, 2011) in accordance with institutional ethical standards and the Declaration of Helsinki. Written informed consent was obtained from all participants prior to randomization. [Insert Institutional Ethics Committee Approval Reference Number prior to submission.]

### Data Availability Statement

De-identified individual participant data (with all direct identifiers removed and participant ages aggregated into non-overlapping 5-year age ranges in accordance with medRxiv privacy standards) are provided as a supplementary dataset and are available from the corresponding author upon reasonable academic request.

