## Supplementary material for "Efficacy and Safety of Low-Dose Oral Modafinil (100 mg Daily) for Cancer-Related Fatigue in Patients Undergoing Curative Radiotherapy: A Stratified, Single-Blind, Randomized Placebo-Controlled Trial": Consort Checklist

**CONSORT 2010 Checklist of Information to Include When Reporting a Randomized Trial**

*Trial: Efficacy and Safety of Low-Dose Oral Modafinil (100 mg Daily) for Cancer-Related Fatigue in Patients Undergoing Curative Radiotherapy | ClinicalTrials.gov Identifier: NCT01440621 (https://clinicaltrials.gov/study/NCT01440621)*

| **Section / Topic** | **Item No** | **Checklist Item** | **Reported in Section** |
| --- | --- | --- | --- |
| Title and abstract | 1a | Identification as a randomised trial in the title | Title Page |
|  | 1b | Structured summary of trial design, methods, results, and conclusions | Abstract |
| Introduction | 2a | Scientific background and explanation of rationale | Section 1 (Introduction) |
|  | 2b | Specific objectives or hypotheses | Section 1 (Introduction) |
| Methods: Trial design | 3a | Description of trial design (parallel, 1:1 stratified) including allocation ratio | Section 2.1 & 2.3 |
|  | 3b | Important changes to methods after trial commencement, with reasons | N/A (No changes) |
| Methods: Participants | 4a | Eligibility criteria for participants | Section 2.2 |
|  | 4b | Settings and locations where the data were collected | Section 2.1 (IGMC Shimla) |
| Methods: Interventions | 5 | Interventions for each group with sufficient details to allow replication | Section 2.4 |
| Methods: Outcomes | 6a | Completely defined pre-specified primary and secondary outcome measures | Section 2.5 |
|  | 6b | Any changes to trial outcomes after the trial commenced, with reasons | N/A (No changes) |
| Methods: Sample size | 7a | How sample size was determined (1-year prospective enrollment cohort) | Section 2.1 & 3.1 |
|  | 7b | Explanation of any interim analyses and stopping guidelines | N/A |
| Methods: Randomisation | 8a | Method used to generate the random allocation sequence | Section 2.3 |
|  | 8b | Type of randomisation; details of stratification factors | Section 2.3 |
|  | 9 | Mechanism used to implement the random allocation sequence | Section 2.3 |
|  | 10 | Who generated allocation sequence, enrolled, and assigned participants | Section 2.3 |
| Methods: Blinding | 11a | Who was blinded after assignment to interventions (single-blind: patients) | Section 2.3 |
|  | 11b | Description of the similarity of interventions (matching pyridoxine 10 mg) | Section 2.4 |
| Methods: Statistical | 12a | Statistical methods used to compare groups for primary & secondary outcomes | Section 2.6 |
|  | 12b | Methods for additional analyses, such as subgroup analyses | Section 2.6 |
| Results: Participant flow | 13a | Numbers randomly assigned, received treatment, and analysed per group | Section 3.1 & Figure 1 |
|  | 13b | Losses and exclusions after randomisation, together with reasons | Section 3.1 & Figure 1 |
| Results: Recruitment | 14a | Dates defining the periods of recruitment and follow-up | Section 2.1 & 3.1 |
|  | 14b | Why the trial ended or was stopped (completed planned 1-year accrual) | Section 2.1 |
| Results: Baseline data | 15 | Table showing baseline demographic and clinical characteristics per group | Table 1 |
| Results: Numbers analysed | 16 | Number of participants (denominator) included in each analysis | Tables 1–3 & Figure 1 |
| Results: Outcomes | 17a | Results for each group, estimated effect size and precision (95% CI) | Section 3.2–3.3 & Table 2 |
|  | 17b | For binary outcomes (KPS shifts), absolute differences and p-values | Section 3.3 & Table 2 |
| Results: Ancillary | 18 | Results of subgroup analyses (baseline severity, age, site, modality) | Section 3.4 & Table 3 |
| Results: Harms | 19 | All important harms or unintended effects in each group (BP, nausea, stroke) | Section 3.1 & 3.5, Table 2 |
| Discussion | 20 | Trial limitations, addressing sources of potential bias and imprecision | Section 4 (Discussion) |
|  | 21 | Generalisability (external validity, applicability) of trial findings | Section 4 (Discussion) |
|  | 22 | Interpretation consistent with results, balancing benefits and harms | Section 4 & 5 |
| Other information | 23 | Registration number and name of trial registry (ClinicalTrials.gov NCT01440621) | Abstract, Sec 2.1, Decl. |
|  | 24 | Where the full trial protocol can be accessed (https://clinicaltrials.gov/study/NCT01440621) | Abstract, Sec 2.1, Decl. |
|  | 25 | Sources of funding and other support; role of funders | Declarations |
